# Improving evidence-based practice across professional boundaries: Pilot implementation evaluation of an interprofessional journal club toolkit in a hospice setting

**DOI:** 10.64898/2026.12.23.26371342

**Authors:** Amara Callistus Nwosu, Catherine Eddy, Paula Brown, Thomas Steele, Sarah Stanley

**Affiliations:** Lancaster Medical School, Lancaster University, Lancaster, United Kingdom. Lancaster, LA1 4YG, United Kingdom; Marie Curie Hospice Liverpool, Liverpool, United Kingdom; Palliative Care Unit, University of Liverpool, Liverpool, UK; St Mary’s Hospice, Ulverston, UK; Liverpool University Hospitals NHS Foundation Trust, Liverpool, UK; Liverpool John Moores University, Liverpool, UK; Marie Curie North West, Liverpool, Merseyside, UK

**Keywords:** Interprofessional education, Interprofessional collaboration, Journal club, Palliative care, Hospice, Quality improvement, Research

## Abstract

**Background:** Interprofessional collaboration is essential for holistic palliative care, yet hospices often lack shared educational structures to build research skills. Traditional journal clubs are typically doctor-centric, hierarchical, and exclude wider clinical and non-clinical staff. Interprofessional journal clubs offer an opportunity to overcome these barriers and strengthen palliative care practice.

**Aims:** To evaluate the feasibility, acceptability, and interprofessional impact of using a structured toolkit to establish an interprofessional journal club in a hospice

**Methods:** A six-month pilot implementation evaluation was conducted in a hospice in the north of England. A local implementation team delivered six monthly sessions. Engagement and experiences were assessed using attendance records and a post-study electronic questionnaire of attendees (combining descriptive statistics and thematic analysis of free-text responses).

**Results:** Six sessions recorded 79 cumulative attendances across clinical and non-clinical roles. Of 42 attendees, 21 completed the survey (50% response rate); all rated the journal clubs useful, and all presenters enjoyed presenting (*n* = 9/9, 100%). Only 9.5% (*n* = 2) felt intimidated, while 52.4% (*n* = 11) reported no barriers. Four qualitative themes emerged: breaking down silos, psychological safety and non-hierarchical learning, translating evidence into practice, and challenges for wider reach.

**Conclusions:** This study demonstrated that a structured, interprofessional journal club toolkit can democratise workplace learning, enhance collaboration, and support quality improvement across clinical and non-clinical hospice staff. Multi-site, longitudinal studies are needed to evaluate sustained adoption across diverse settings and long-term impacts on staff and service outcomes.

## Introduction

Interprofessional collaboration and education are essential for improving patient safety, clinical effectiveness, and team resilience.[1, 2, 3] Palliative and hospice care depends on this collaboration, requiring coordination across medicine, nursing, allied health, psychosocial support, and operational services.[4, 5] Research-active healthcare settings achieve better patient outcomes, higher care quality, and greater staff satisfaction.[6, 7] However, specialist palliative care inpatient units (known as hospices in some health economies like the United Kingdom[8]) traditionally have low levels of research engagement, [5, 9] as many lack the embedded academic infrastructure needed to build research skills across clinical and non-clinical teams.[5, 9] Consequently, bespoke approaches, such as journal clubs, are needed to foster a research-active culture in these settings.[9]

Journal clubs offer a practical way to share evidence, develop research skills, and foster a research-oriented culture.[10, 11, 12] Yet traditional journal clubs remain largely physician-centric, and hierarchical.[11, 13, 14] Historically, journal clubs supported postgraduate medical training, often focusing on a small range or medical issues, which subsequently excludes the wider non-medical workforce.[13, 15, 16] Journal clubs built around postgraduate medical training can be unsustainable long-term, as session planning is disrupted when coordinating medical trainees rotate to new placements or are unavailable.[15] Even online palliative care initiatives, such as the X-based (formerly Twitter) journal club, have proved difficult to sustain long-term.[17]

An interprofessional journal club model offers a practical way to address these gaps. For this project, we used an established multidisciplinary model from a UK hospice (*Marie Curie version of the Palliative Care Journal Club Toolkit* [12]), which provides stepwise guidance and accessible appraisal templates for clinical and non-clinical teams, and implemented it in a hospice to test its feasibility for fostering inclusive learning and service improvement.

## Aim

This study aimed to pilot test the *Palliative Care Journal Club Toolkit* at a hospice in the north of England. Specifically, we sought to assess its feasibility and acceptability across clinical and non-clinical occupational groups, evaluate its impact on interprofessional team dynamics and collaborative practice, and establish a transferable framework for non-hierarchical learning in other care settings.

## Materials and Methods

### Design

This study was a six-month pilot implementation evaluation assessing the feasibility, acceptability, and interprofessional impact of the *Palliative Care Journal Club Toolkit* in an independent hospice. Engagement was evaluated using session attendance logs alongside a post-pilot electronic survey combining quantitative items and qualitative free-text responses. Semi-structured interviews were also conducted with members of the local implementation team and senior leadership to evaluate practical and operational aspects of using the Toolkit and to inform refinements prior to national dissemination.

### Development of Toolkit

The Palliative Care Journal Club Toolkit was developed collaboratively by clinical and academic researchers from Marie Curie Hospice Liverpool and Lancaster University between 2018 and 2022 (Appendix - Marie Curie version of the ‘Palliative Care Journal Club Toolkit’). The resource was informed by the longitudinal successes, pedagogical adjustments, and participant feedback from an established interprofessional journal club model initiated at Marie Curie Hospice Liverpool.

The Toolkit was an open-access, digital and print resource, providing a structured, stepwise implementation pathway. It provides comprehensive operational materials, comprising of:

1. Defined aims, core competencies, and organisational governance structures.
2. Role descriptions and guidance for the journal club leadership team.
3. Guidance for paper selection, featuring curated examples of practice-relevant research.
4. Critical appraisal templates adapted for non-academic readers.
5. Session facilitation guidance to support delivery, promote learning and engagement.
6. Standardised administrative templates (including email recruitment invitations, session registers, post-session summary templates, archive logs, quality improvement trackers, and formal presenter certificates).

### Population

This study involved staff and volunteers across clinical and non-clinical departments at an independent charitable hospice in the North of England.

### Sampling

Participants were recruited from one hospice employing approximately 60 healthcare staff, operating an 8-bed inpatient unit, day services, and community palliative care teams. The hospice provides specialist palliative and end-of-life care across a wide geographical catchment area in the North of England serving a mixed urban, rural, and coastal population characterised by rural sparsity alongside pockets of significant socioeconomic deprivation.[18] Prior to this study, the hospice had no established journal club.

### Study development and implementation

External academic facilitators from the development team conducted initial scoping and mentoring meetings (delivered virtually via Microsoft Teams) with clinical and educational leads at the Hospice. These meetings established the local ’Journal Club Implementation Team’, led by the hospice education facilitator who further developed develop a process to run the journal club sessions in the hospice.

### The Journal club intervention

Six monthly journal club sessions were conducted in the hospice’s dedicated education suite. The external development team provided remote supportive mentoring via Microsoft Teams every 1–2 weeks to review progress, troubleshoot and offer advice.

The intervention was delivered according to the Toolkit protocol. Prior to each session, promotional notices and calendar invitations were circulated hospice-wide via internal email by the education facilitator, inviting all staff and volunteers to present. Sessions were held monthly and lasted 60 minutes. A member of staff (from any discipline or seniority) volunteered to present a paper of their choice (based on their interest). The education facilitator chaired each session, welcomed participants and documented discussion points. The education facilitator guided the group discussion around three practice-focused questions:

1. What are the main findings?
2. Should this change our practice?
3. What are the future questions/implications for our team?

Following the conclusion of the journal club meeting the education facilitator produced a word document summary of the journal club discussion, which was distributed via email across the hospice within a week. Presenters were also emailed certificates for their professional development and revalidation portfolios.

### Recruitment

A paper sign-in register was used to record attendee names and roles at each journal club session. At the conclusion of six sessions, the local implementation team distributed an electronic invitation email containing the Participant Information Sheet (PIS) and a link to the online survey to all unique attendees recorded on the session registers. Consent was obtained electronically. Inclusion criteria for the electronic survey were: (1) adults aged ≥18 years; (2) current employee or volunteer at the Hospice and (3) attended one or more journal club sessions; and (4) provision of informed consent.

### Data Collection

Study data collection was undertaken between 1st November 2024 and 2nd April 2025. Data were gathered through three complementary sources:

1. Attendance: We recorded total and individual attendance for sessions.
2. Electronic questionnaire: Data were recorded using a Qualtrics survey (Qualtrics, Provo, UT), which was informed by published literature on hospice research barriers.[5, 9] All attendees providing consent to participate received an email following conclusion of the final (sixth) journal club session. The questionnaire comprised 15 items combining categorical selections, 5-point Likert scales, and open-ended text questions. Items captured: respondent professional role; session attendance frequency; presenting experiences and future presentation willingness; overall perceived usefulness (rated from 1 = ’Not at all useful’ to 5 = ’Extremely useful’); perceived educational and practice relevance; feelings of psychological safety or intimidation; and open qualitative reflections regarding positive aspects of the sessions and structural recommendations for improvement. The survey opened on 5th March 2025 and remained accessible for four weeks, closing on 2nd April 2025. To optimise response rates, automated electronic reminders were circulated at two weeks (18th March 2025), three weeks (27th March 2025), and 24 hours prior to survey closure (1st April 2025).
3. Implementation team feedback: Following the close of the six-month study, four members of the local implementation team and senior hospice management (n = 4) participated in semi-structured interviews (conducted by researcher (SS) on Microsoft Teams, lasting between 30 and 60 minutes). All interviews were transcribed verbatim and pseudonymised prior to qualitative analysis. These interviews focused on operational barriers, practical facilitation logistics, and sustainability factors to inform iterative improvements to the Toolkit. Full details of the interview procedures, findings, and specific amendments made to the finalised Toolkit are provided in the supplementary files (Appendix - Implementation Team Interviews and Refinements to the Palliative Care Journal Club Toolkit).

### Data Analysis

Data were analysed as follows:

• Survey data – quantitative: Data were analysed with Microsoft Excel and analysed using descriptive statistical methods. Frequencies and percentages (n, %) along with summary statistics (mean, standard deviation, and range) were used to describe the data as appropriate.

• Survey data – free text: Free-text responses from the electronic evaluation questionnaire were analysed using reflexive thematic analysis following Braun and Clarke’s six-phase framework.[19] Free-text entries were read repeatedly for familiarisation, coded, and grouped into broader themes reflecting interprofessional culture, flattening of hierarchies, and operational challenges.

Analysis commenced with analysis of free-text comments to achieve data immersion and familiarisation. Initial codes were reviewed, sorted, and aggregated into broader candidate themes. Themes were iteratively refined, defined, and checked against the original extracts prior to reporting. Table formatting was assisted by Gemini Notebook (NotebookLM; version not specified by the platform); all data, values, and final layouts were verified by the authors.

## Ethics Approval and Consent to Participate

Ethical approval for this study was granted by the London – Brighton & Sussex NHS Research Ethics Committee (REC reference: 23/PR/1196; IRAS Project ID: 325173). Lancaster University (United Kingdom) was the study sponsor.

## RESULTS

### Demographics and interprofessional engagement in the journal club meeting

Six journal club sessions were conducted between August 2024 and February 2025 (Table 1). Across the six sessions, cumulative attendance was 79 (consisting of 77 staff members and two students), representing 42 unique attendees across the organisation. Attendance per session ranged between 10 and 16 participants (mean = 13.17 (SD = 2.48), median = 13.0).

**Table 1:**
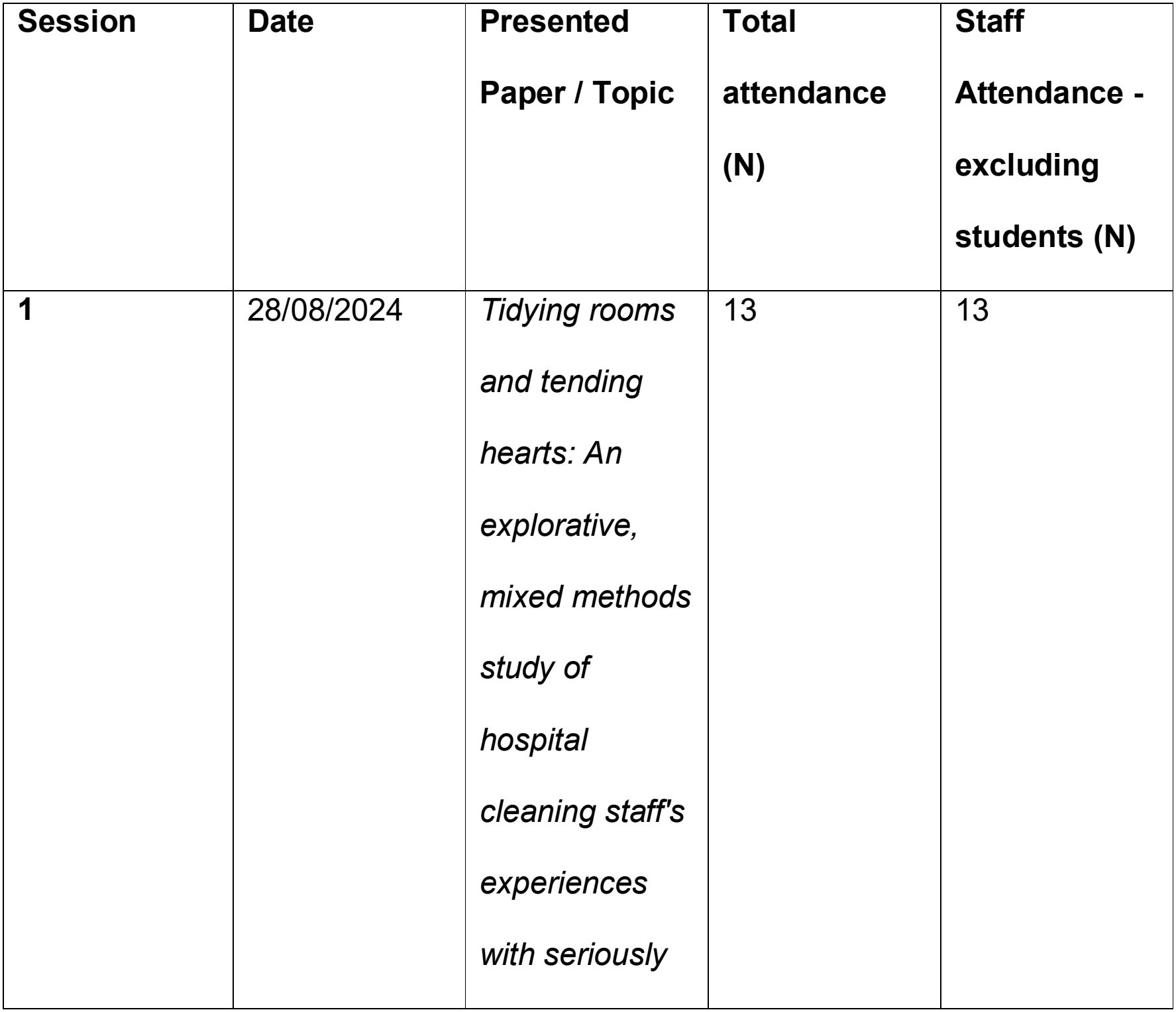
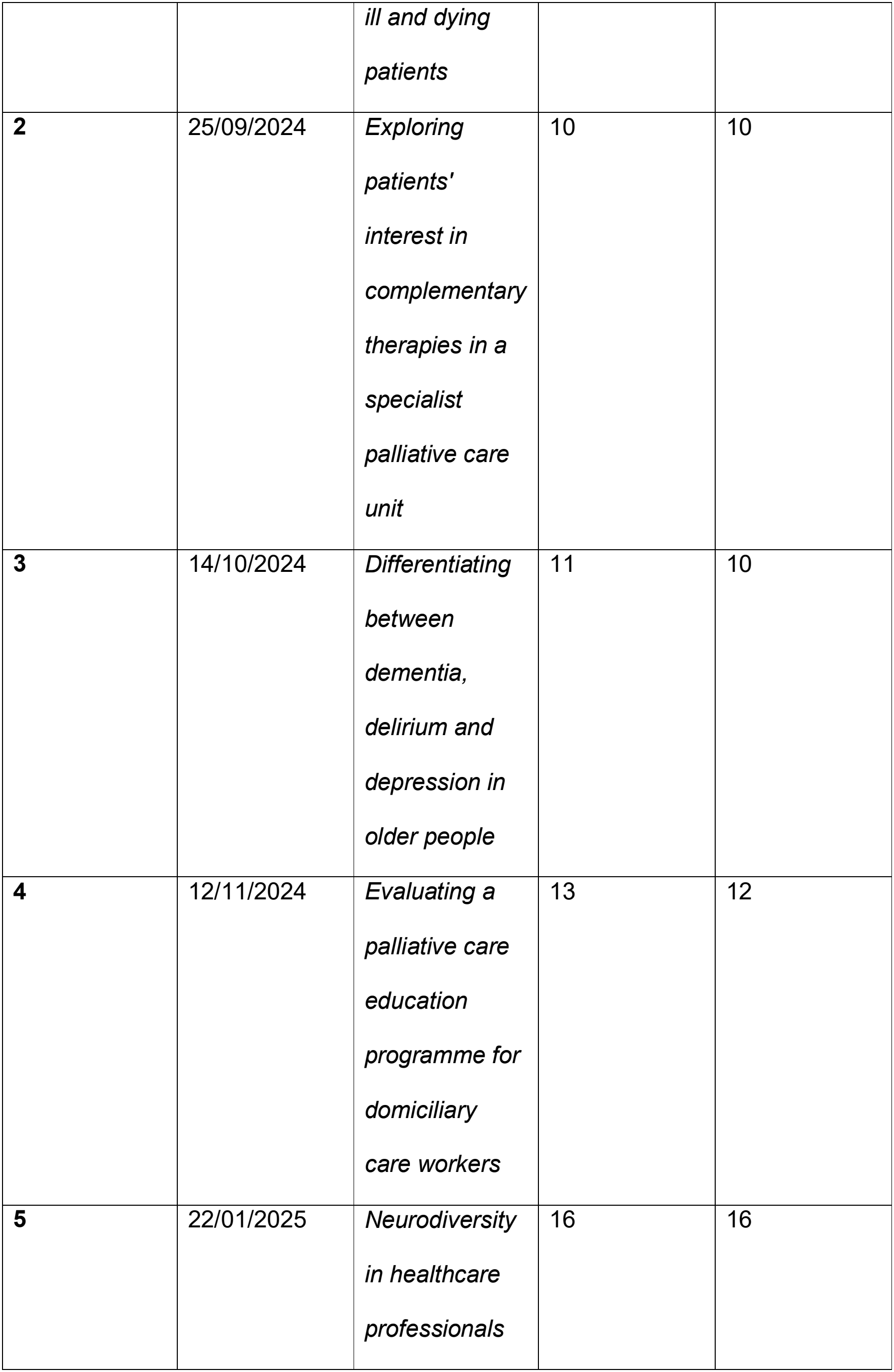
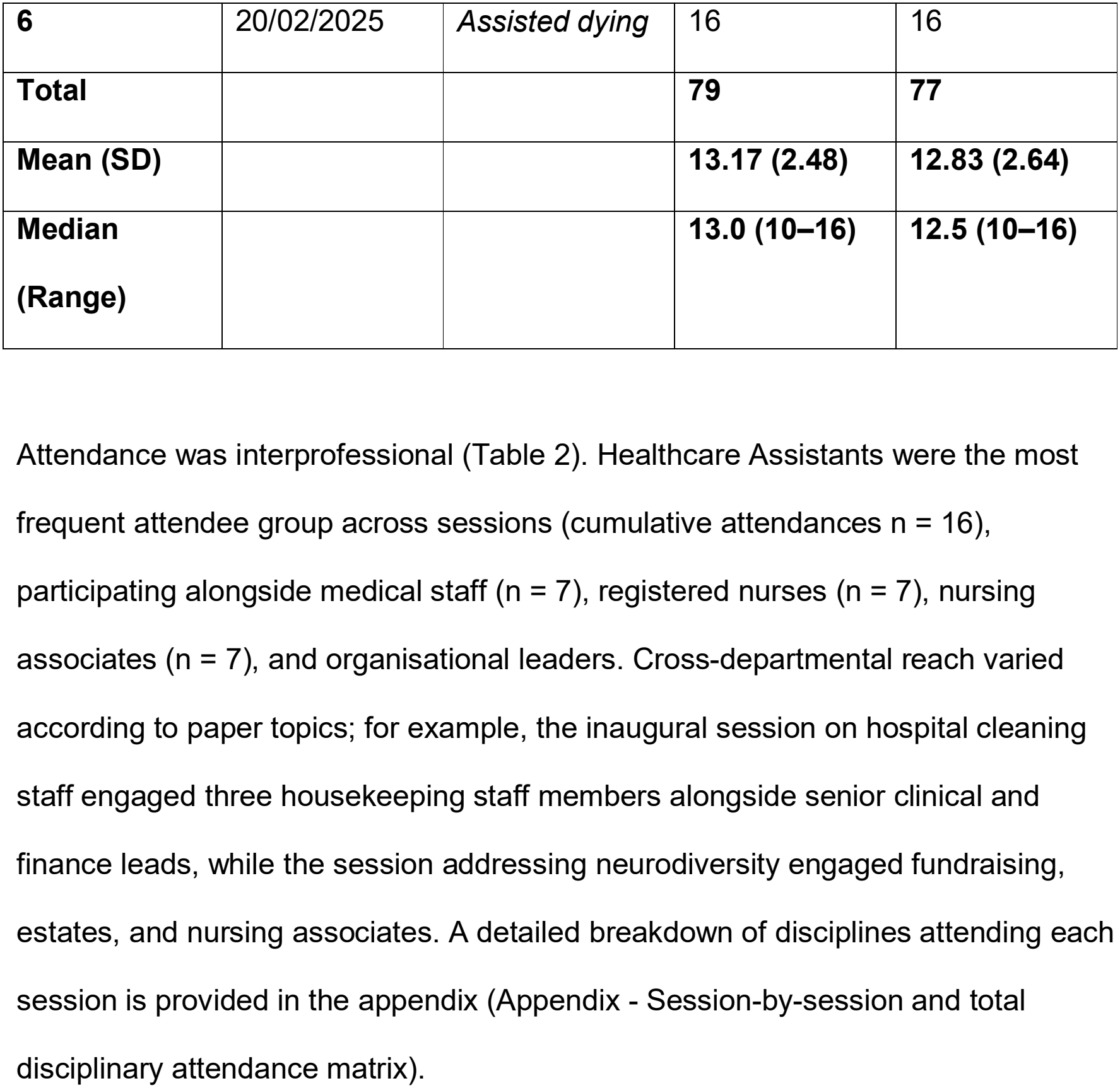
Journal club session topics and attendance.

| **Session** | **Date** | **Presented Paper / Topic** | **Total attendance (N)** | **Staff Attendance - excluding students (N)** |
|---|---|---|---|---|
| **1** | 28/08/2024 | *Tidying rooms and tending hearts: An explorative, mixed methods study of hospital cleaning staff's experiences with seriously ill and dying patients* | 13 | 13 |
| **2** | 25/09/2024 | *Exploring patients' interest in complementary therapies in a specialist palliative care unit* | 10 | 10 |
| **3** | 14/10/2024 | *Differentiating between dementia, delirium and depression in older people* | 11 | 10 |
| **4** | 12/11/2024 | *Evaluating a palliative care education programme for domiciliary care workers* | 13 | 12 |
| **5** | 22/01/2025 | *Neurodiversity in healthcare professionals* | 16 | 16 |
| **6** | 20/02/2025 | *Assisted dying* | 16 | 16 |
| **Total** |  |  | **79** | **77** |
| **Mean (SD)** |  |  | **13.17 (2.48)** | **12.83 (2.64)** |
| **Median (Range)** |  |  | **13.0 (10–16)** | **12.5 (10–16)** |

Attendance was interprofessional (Table 2). Healthcare Assistants were the most frequent attendee group across sessions (cumulative attendances n = 16), participating alongside medical staff (n = 7), registered nurses (n = 7), nursing associates (n = 7), and organisational leaders. Cross-departmental reach varied according to paper topics; for example, the inaugural session on hospital cleaning staff engaged three housekeeping staff members alongside senior clinical and finance leads, while the session addressing neurodiversity engaged fundraising, estates, and nursing associates. A detailed breakdown of disciplines attending each session is provided in the appendix (Appendix - Session-by-session and total disciplinary attendance matrix).

**Table 2:** Journal club attendance by role.

| **Role** | **Staff attendance N (%)** | **Total attendees N (%)** |
|---|---|---|
| **Clinical, Nursing & Medical** | **52 (67.5%)** | **52 (65.8%)** |
| *Healthcare Assistant* | 16 (20.8%) | 16 (20.3%) |
| *Physician* | 7 (9.1%) | 7 (8.9%) |
| *Nurse* | 7 (9.1%) | 7 (8.9%) |
| *Advanced Nurse Practitioner* | 5 (6.5%) | 5 (6.3%) |
| *Trainee Nursing Associate* | 4 (5.2%) | 4 (5.1%) |
| *Registered Nursing Associate* | 3 (3.9%) | 3 (3.8%) |
| *Ward Sister* | 3 (3.9%) | 3 (3.8%) |
| *Complementary Therapist* | 3 (3.9%) | 3 (3.8%) |
| *Dementia Specialist* | 2 (2.6%) | 2 (2.5%) |
| *Clinical Lead* | 1 (1.3%) | 1 (1.3%) |
| *Community Care Team Nurse* | 1 (1.3%) | 1 (1.3%) |
| **Operational, Facilities & Corporate** | **13 (16.9%)** | **13 (16.5%)** |
| *Housekeeper* | 3 (3.9%) | 3 (3.8%) |
| *Communications* | 3 (3.9%) | 3 (3.8%) |
| *Fundraising Team* | 3 (3.9%) | 3 (3.8%) |
| *Estates Manager* | 2 (2.6%) | 2 (2.5%) |
| *Head of Finance* | 1 (1.3%) | 1 (1.3%) |
| *Events Manager* | 1 (1.3%) | 1 (1.3%) |
| **Hospice Leadership, Education & Quality Improvement** | **12 (15.6%)** | **12 (15.2%)** |
| *Education Facilitator* | 5 (6.5%) | 5 (6.3%) |
| *Head of Clinical Care* | 4 (5.2%) | 4 (5.1%) |
| *Quality Improvement Lead* | 3 (3.9%) | 3 (3.8%) |
| **Students\*** | **-** | **2 (2.5%)** |
| **Total attendance** | **77 (100.0%)** | **79 (100.0%)** |

*\*Note: Two students attended educational meetings but were excluded from study survey eligibility as they were not hospice employees or volunteers.*

### Questionnaire results

Twenty-one of the 42 attendees (50% response rate) completed the evaluation questionnaire (Table 3). Respondents represented a cross-section of hospice staff across clinical, educational, and operational roles. Over half of respondents (n = 11, 52.4%) worked in clinical, medical, or nursing roles. Education and quality improvement personnel accounted for 19.0% (n = 4) of respondents. Notably, over a quarter of respondents (n = 6, 28.6%) represented non-clinical roles, such as housekeeping staff and managers (n = 3, 14.3%), estates management (n = 1, 4.8%), the head of fundraising (n = 1, 4.8%), and a philanthropic giving manager (n = 1, 4.8%). Most respondents attended either one to two (n=10, 47.6%), or three to four journal club sessions (n = 9, 42.9%). Nine respondents (42.9%) had delivered a presentation.

**Table 3:** Survey participant characteristics (N = 21)

| **Characteristic** |  | **N (%)** |
|---|---|---|
| **Professional Role** |  |  |
| Clinical, Medical & Nursing |  | **11 (52.4)** |
|  | *Nurse* | 2 (9.5) |
|  | *Clinical Lead* | 2 (9.5) |
|  | *Nursing Associate* | 2 (9.5) |
|  | *Healthcare Assistant* | 2 (9.5) |
|  | *Dementia Specialist Nurse* | 1 (4.8) |
|  | *Hospice Doctor* | 1 (4.8) |
|  | *Complementary Therapist* | 1 (4.8) |
| Operational, Facilities & Fundraising |  | **6 (28.6)** |
|  | *Housekeeping* | 3 (14.3) |
|  | *Health & Safety and Estates Manager* | 1 (4.8) |
|  | *Head of Fundraising* | 1 (4.8) |
|  | *Philanthropic Giving Manager* | 1 (4.8) |
| Education & Quality Improvement |  | **4 (19.0)** |
|  | *Education Facilitator* | 3 (14.3) |
|  | *Quality Improvement Lead* | 1 (4.8) |
| **Number of journal clubs attended (total sessions = 6)** |  |  |
|  | 1–2 sessions | 10 (47.6) |
|  | 3–4 sessions | 9 (42.9) |
|  | 5–6 sessions | 2 (9.5) |
| **Presentation experience at journal club** |  |  |
|  | No experience | 12 (57.1) |
|  | Previous experience | 9 (42.9) |
| **Enjoyment of presenting (n = 9 presenters)** |  |  |
|  | Enjoyed presenting | 9 (100.0) |
|  | Did not enjoy presenting | 0 (0.0) |
| **Willingness to present in future sessions** |  |  |
|  | Previously presented and would present again | 8 (38.1) |
|  | Not previously presented and would not present again | 5 (23.8) |
|  | Not previously presented and would present in future | 4 (19.0) |
|  | Missing | 3 (14.3) |
|  | Previously presented and would not present again | 1 (4.8) |

### Perceptions of benefit of journal club

All respondents found the journal club useful, with the majority scoring it as ’very useful’ (n=13, 61.9%) or ’extremely useful’ (n = 5, 23.8%). Participants stated that benefits the journal club were its education focus (n=20, 95.2%), relevancy to practice (n=18, 85.7%), its interprofessional scope (n=15, 71.4%) and the generation of research questions for practice (n= 8, 38.1%).

Most respondents reported no difficulties with the journal club (n=11, 52.4%) (Table 4). Where barriers were noted, these were primarily practical (n=5, 23.8%), such as clinical workload pressures, shift handovers conflicting with session times, and occasional technical or audiovisual issues. A minority reported feeling intimidated (n = 2, 9.5%), and no respondents felt the sessions were too long or irrelevant to practice.

**Table 4:** Staff perceptions of usefulness, benefits and barriers of journal club (N = 21)

| **Item** |  | **N (%)** |
|---|---|---|
| **Perceived usefulness of Journal Club** |  | *(Mean = 4.05, SD = 0.72, Range: 2–5)* |
| Extremely useful |  | 5 (23.8) |
| Very useful |  | 13 (61.9) |
| Moderately useful |  | 2 (9.5) |
| Slightly useful |  | 1 (4.8) |
| Not at all useful |  | 0 (0.0) |
| **Positive aspects and benefits** *(select all that apply)* |  |  |
| It is educational |  | 20 (95.2) |
| It is relevant to my practice |  | 18 (85.7) |
| The interprofessional structure |  | 15 (71.4) |
| Useful for developing research questions |  | 8 (38.1) |
| Other (e.g., quality improvement discussions, hearing diverse views) |  | 2 (9.5) |
| **Difficulties and barriers** *(select all that apply)* |  |  |
| None* |  | 11 (52.4) |
| Other |  | 5 (23.8) |
|  | *clinical workload and shift conflicts* | *3* |
|  | *variable topic relevance* | *1* |
|  | *desire to widen invitations to off-site community teams* | *1* |
| It is intimidating |  | 2 (9.5) |
| Technological or audiovisual setup issues |  | 2 (9.5) |
| Missing |  | 1 (4.8) |
| It is not relevant to my practice |  | 0 (0.0) |

*\*Qualitative analysis of free-text responses confirmed that 11 respondents selected 'Other' because the online survey item was mandatory and had no dedicated 'None' option; all 11 stated that they found nothing negative.*

### Qualitative Survey responses

Qualitative free-text findings were summarised into four themes: (1) breaking down professional silos, (2) creating a psychologically safe, non-hierarchical learning space, (3) shared learning and evidence into practice, and (4) challenges and opportunities for wider reach. The full coding framework, detailing the progression from initial codes and developing themes to final themes with illustrative quotes, is provided in the Appendix (Appendix - Qualitative coding framework: staff experiences of the interprofessional journal club).

#### Breaking down professional silos

The interprofessional structure was deemed beneficial to education by most respondents (n =15, 71.4%) (Table 4), with respondents highlighting how a shared forum dismantled professional silos and fostered mutual role recognition.

Housekeeping staff emphasised feeling valued and integrated into the wider care team:

*“Found it interesting. It was nice sharing my role with the wider team. Making them aware we aren’t just cleaners. It was really good, different to what I do in my normal day to day.” (Non-clinical staff)*

*“Interesting and our role is more than just housekeeping and it’s good for others to know what we do.” (Non-clinical staff)*

Clinical and operational colleagues similarly valued hearing perspectives outside their own departments, noting that this challenged assumptions about who belongs in academic discussions.

*“An opportunity to get together with colleagues from across all areas of the Hospice – both clinical and non-clinical and hear the views, opinions and experiences from a broader range of people.” (Clinical staff)*.

*“I really enjoyed getting together with people from other hospice departments and debating the content of the journal, having to think about other perspectives and opinions… I enjoyed the academic rigour which I don’t have in my personal team. The sense of being in something special with my colleagues.” (Non-clinical staff)*.

#### Creating a psychologically safe, non-hierarchical learning space

Respondents suggested that the journal clubs were viewed as informal, welcoming, and non-judgmental. Nine respondents (42.9%) had presented a paper, and all described the experience as enjoyable (n=9, 100%). Furthermore, 57.1% of all respondents (*n* = 12), comprising eight previous presenters and four staff who had not yet presented, indicated willingness to present at future meetings.

*“I enjoyed the discussions that were had at the journal club as we all bring our own opinions. No one was made to feel differently because of their opinion. Different departments came to the journal club not just clinical which also gave a different point of view. I feel that journal club is inclusive for all.” (Clinical staff)*

*“They were an interactive way of learning more about a particular area of study… It prompted good, wide debates in a safe space that really helped to increase understanding about other colleagues’ beliefs and values.” (Clinical staff)*

#### Shared learning and evidence into practice

The journal club was rated positively for its educational value and relevance to hospice practice (Table 4). All respondents rated it useful (*n* = 21, 100%), most considered it relevant to practice (*n* = 18, 85.7%), and eight (38.1%) found it useful for developing research questions. No respondents felt the sessions were too long or irrelevant to practice. Beyond immediate educational engagement, the journal club as a catalyst for local clinical improvement, quality improvement activity, and research.

*“We have also been able to implement changes which have been beneficial to us all. It has been a very enjoyable and rewarding experience.” (Clinical staff)*

*“The chance to come together and everyone to have a voice really appeals to me… [It is about] identifying areas for change, learning new subjects, being part of a debate.” (Education staff)*

The project developed presenter capacity for the future, with 12 (57.1%) respondents stating their willingness to present at a future meeting. Attendees valued the broad range of topics presented, which were chosen to appeal to the interests of multi-disciplinary staff across the hospice.

*“I liked taking time out of the day to consider wider topics that effect the hospice e.g. Neurodiversity, Assisted Dying.” (Clinical staff)*

*“I really enjoyed getting together with people from other hospice departments and debating the content of the journal, having to think about other perspectives and opinions. It felt good to be looking ahead at possible outcomes from each session being better understanding and improved care.” (Non-clinical staff)*

#### Challenges and opportunities for wider reach

Sixteen (76.2%) respondents selected ‘other’ when asked to identify difficulties or aspects of the journal club; however, the free text responses clarified that 11 (52.4%) people selecting this option had no problems and only selected ‘other’ because the question was mandatory. After classifying these 11 responses into a ’none’ category, 23.8% (n = 5) reported challenges. Respondents described clinical workload issues (*n* = 3, 14.3%), technological issues (n = 2, 9.5%), administrative workload teams (*n* = 1, 4.8%), topic relevance (*n* = 1, 4.8%), and a desire to widen invitations to off-site community teams (*n* = 1, 4.8%).

Suggestions to sustain the journal club from respondents included varying days and times of sessions, running duplicate sessions, and expanding participation with non-clinical staff, community teams and external organisations:

*“Vary the days and times to enable more people to access the club.” (Unknown role)*

*“Sometimes the journal club could be more inclusive and invite from further afield i.e. community teams.” (Unknown role)*

## Discussion

### Summary

This pilot implementation study demonstrated that implementing a structured, stepwise *Palliative Care Journal Club Toolkit* successfully democratised workplace learning in an independent hospice, dismantling traditional medical hierarchies to create an inclusive, interprofessional forum that bridged organisational silos and contributed to quality improvement (QI) and research capacity.

### Unique, new knowledge and strengths of the study

To our knowledge, this is the first study in the interprofessional literature to test a reproducible implementation toolkit designed specifically to break down professional hierarchies in community hospice education. While widely used in clinical training, this study shows that journal clubs can also support non-hierarchical education and evidence translation across interprofessional teams.

Our work aligns with Centre for the Advancement of Interprofessional Education (CAIPE) principles of parity, mutual role recognition, and collaborative practice.[1] Further, the study establishes a transferable framework for non-hierarchical workplace learning by using a de-medicalised learning process, by firstly focusing the critical appraisal on three practice-focused questions (*What are the main findings? Should this change our practice? What are the future research questions?*) and secondly, providing a structured framework to translate this journal club model to other healthcare settings.

### Comparison with previous work

Our success in delivering an interdisciplinary journal club contrasts with previous medical education literature, which typically describes journal clubs as unsustainable, focused solely on postgraduate doctors, and lacking interprofessional involvement, often ending once the coordinating trainees are unavailable.[11, 16] Previous palliative care online initiatives, such as the Twitter-based palliative care journal club, demonstrate the potential of interprofessional discussion, but these initiatives are difficult to sustain long-term.[17]

Our findings align with evidence that structured interprofessional education improves collaborative attitudes and guideline adherence, while clinical evidence-based practice frameworks strengthen team cohesion and care.[20, 21] International competency frameworks further emphasize that shared, practice-embedded learning clarifies roles and responsibilities while fostering collaborative leadership and shared decision-making. [22, 23] [2] [3]

Building on these principles of shared workplace learning, our study expands the palliative care interprofessional journal club model developed at Marie Curie Hospice Liverpool,[12] to address the priority of embedding research activity with hospices.[5] Our findings broaden the definition of the healthcare team to include operational and facilities staff, recognising their interdependency with clinical practitioners in delivering holistic care and sustaining an inclusive learning culture. This contrasts with existing interprofessional literature, which typically focuses on bedside clinicians such as physicians, nurses, and pharmacists.[4, 11, 16] [14]

### Limitations

This small, single-site feasibility study was conducted in one hospice over six months, so the findings may not transfer to other settings or longer timeframes. Success relied heavily on a motivated facilitator and implementation team; organisations lacking similar local enthusiasm or a shared physical hub, which anchored our sessions despite hybrid options, may not achieve comparable engagement.

Furthermore, relying on a brief questionnaire introduces self-selection bias and lacks the depth of qualitative interviews with attendees. Finally, while participants perceived benefits for staff development and quality improvement, evaluating objective clinical or service outcomes was out of scope of this study and requires further research.

### Implications for practice, policy, and research

We published the *Marie Curie version of the Palliative Care Journal Club Toolkit* in November 2025 as a free, open-access resource on the Marie Curie website[24] following feedback from the implementation team (Supplementary file – interview process). For clinical practice, organisations adopting the Toolkit should actively encourage practices to promote engagement and accessibility for staff and volunteers. Inclusive facilitation of journal club sessions is important to prevent negative hierarchical attitudes for attendees. Beyond specialist palliative care, the Toolkit’s simple format transfers easily to primary care networks, care homes, and hospital teams, reflecting wider evidence supporting adaptable, interprofessional work-based journal clubs across healthcare settings.[10, 11]

From a policy perspective, interprofessional journal clubs directly support initiatives aimed at helping hospices empower staff to improve clinical practice through education and research.[9] Our data demonstrate that this model provides a practical mechanism to advance the international interprofessional education and collaborative practice priorities championed by international agencies.[1, 22, 23]

Future longitudinal, multi-site studies are needed to evaluate the long-term sustainability of this interprofessional journal club model and its measurable impact on clinical outcomes, research activity, and staff dynamics, including retention, joint projects, and conflict reduction.

## Conclusion

This study demonstrated that a structured, interprofessional journal club toolkit can democratise workplace learning, improve collaboration and facilitate quality improvement in clinical and non-clinical hospice staff. Future multi-site, longitudinal studies are needed to assess sustained adoption in diverse and dispersed care settings as well as long-term impacts on staff and service outcomes.

## Funding

Funding was provided by the Marie Curie Research Impact Fund Scheme (Grant reference: RF22-508). Additionally, the clinical and academic posts of authors Amara Callistus Nwosu and Sarah Stanley are supported by Marie Curie.

## Data availability

The datasets generated and analysed during the current study are available within the article and its supplementary files (Appendix), or from the corresponding author upon reasonable request, subject to participant confidentiality safeguards. The finalised *Palliative Care Journal Club Toolkit* is freely available as an open-access resource on the Marie Curie UK website: https://www.mariecurie.org.uk/research-and-policy/research/palliative-care-journal-club-toolkit.

## Appendices

- Qualitative coding framework: staff experiences of the interprofessional journal club.
- Marie Curie version of the ‘Palliative Care Journal Club Toolkit’
- Session-by-session and total disciplinary attendance matrix.
- Implementation Team Interviews and Refinements to the Palliative Care Journal Club Toolkit.

## Competing interests

The authors declare that there are no competing interests.

## Supporting information

Qualitative coding framework: staff experiences of the interprofessional journal club.

Session-by-session and total disciplinary attendance matrix.

Implementation Team Interviews and Refinements to the Palliative Care Journal Club Toolkit.

## Data Availability

The datasets generated and analysed during the current study are available within the article and its supplementary files (Appendix), or from the corresponding author upon reasonable request, subject to participant confidentiality safeguards.

## Notes

### Competing Interest Statement

The authors have declared no competing interest.

### Author Declarations

The London, Brighton & Sussex Research Ethics Committee of the NHS Health Research Authority gave ethical approval for this work (REC reference: 23/PR/1196; IRAS Project ID: 325173; sponsored by Lancaster University).

### Summary of Updates

Correction of author's name from 'Tom' to 'Thomas'. Addition of data availability statement within the manuscript.

