## Supplementary material for "Improving evidence-based practice across professional boundaries: Pilot implementation evaluation of an interprofessional journal club toolkit in a hospice setting": Qualitative coding framework: staff experiences of the interprofessional journal club.

**Appendix: Qualitative coding framework: staff experiences of the interprofessional journal club**

| **Initial Codes** | **Developing Themes** | **Final Themes** | **Illustrative Survey Quotes** |
| --- | --- | --- | --- |
| - Clinical and non-clinical staff learning together - Recognition of non-clinical/operational roles - Sharing role identity with the wider team - Hearing broader viewpoints and experiences - Open communication across hospice areas | - Cross-departmental integration beyond clinical silos - Mutual role recognition and parity of esteem - Valuing diverse perspectives across disciplines | **Breaking down professional silos** | *"It was nice sharing my role with the wider team. Making them aware we aren't just cleaners."*  *"An opportunity to get together with colleagues from across all areas of the Hospice - both clinical and non-clinical..."* |
| - Warm, informal, and relaxed environment - Safe space for open, light-hearted debate - Kind, professional, non-judgmental discussion - Accessible and inclusive for all staff | - Informal, welcoming, and accessible learning climate - Psychological safety and non-judgmental debate | **Creating a psychologically safe, non-hierarchical learning space** | *"It prompted good, wide debates in a safe space that really helped to increase understanding about other colleagues' beliefs and values."*  *"No one was made to feel differently because of their opinion... inclusive for all."* |
| - Informative and educational content - Academic rigour for non-academic teams - Relevance to clinical and non-clinical practice - Broad, contemporary topics - Generating ideas and quality improvement (QI) | - Accessible, practice-relevant continuing education - Engagement with broad, hospice-wide topics (with occasional role-specific relevance gaps) - Translating shared debate into practice change and QI | **Shared learning and evidence into practice** | *"Discussions leading to quality improvements."*  *"We have also been able to implement changes which have been benifical [sic]  to us all."*  *"I liked taking time out of the day to consider wider topics that effect the hospice..."* |
| - Clinical workload and shift-pattern conflicts - Difficulty stepping away from floor duties - Administrative workload - Repeating sessions and varying days and times - Encouraging wider presenting and community/external partnerships | - Time, shift, and administrative constraints - Flexible scheduling and presenter encouragement - Expanding reach to non-clinical, community, and external partner teams | **Challenges and opportunities for wider reach** | *"Nothing, just a struggle to attend with a busy work load*  *"Perhaps 2 sessions for the same topic so everyone has the opportunity to attend."*  *"Sometimes the journal club could be more inclusive and invite from further afield i.e. community teams."* |
