## Supplementary material for "Improving evidence-based practice across professional boundaries: Pilot implementation evaluation of an interprofessional journal club toolkit in a hospice setting": Session-by-session and total disciplinary attendance matrix.

**Appendix: Session-by-session and total disciplinary attendance matrix.**

Across six monthly journal club sessions (August 2024 – February 2025), 79 cumulative attendances (77 staff and two students) were recorded across clinical, operational, and leadership roles, with Healthcare Assistants representing the single largest staff group (20.8% of staff attendances).

| **Role** | **1 (28/08/24) Cleaning staff** | **2 (25/09/24) Complementary therapies** | **3 (14/10/24) Dementia & delirium** | **4 (12/11/24) Domiciliary care** | **5 (22/01/25) Neurodiversity** | **6 (20/02/25) Assisted dying** | **Total Staff n (%)** | **Total Attendances n (%)** |
| --- | --- | --- | --- | --- | --- | --- | --- | --- |
| **Clinical, Nursing & Medical** | **5** | **10** | **7** | **8** | **11** | **11** | **52 (67.5%)** | **52 (65.8%)** |
| Healthcare Assistant | 3 | 3 | 2 | 2 | 4 | 2 | 16 (20.8%) | 16 (20.3%) |
| Physician | 0 | 1 | 2 | 2 | 1 | 1 | 7 (9.1%) | 7 (8.9%) |
| Nurse (Registered Nurse) | 0 | 3 | 0 | 2 | 0 | 2 | 7 (9.1%) | 7 (8.9%) |
| Advanced Nurse Practitioner | 0 | 0 | 1 | 1 | 2 | 1 | 5 (6.5%) | 5 (6.3%) |
| Trainee Nursing Associate | 0 | 1 | 0 | 0 | 1 | 2 | 4 (5.2%) | 4 (5.1%) |
| Registered Nursing Associate | 0 | 0 | 0 | 0 | 3 | 0 | 3 (3.9%) | 3 (3.8%) |
| Ward Sister | 1 | 0 | 1 | 1 | 0 | 0 | 3 (3.9%) | 3 (3.8%) |
| Complementary Therapist* | 0 | 1 | 0 | 0 | 0 | 2 | 3 (3.9%) | 3 (3.8%) |
| Dementia Specialist (Admiral Nurse) | 0 | 0 | 1 | 0 | 0 | 1 | 2 (2.6%) | 2 (2.5%) |
| Clinical Lead | 1 | 0 | 0 | 0 | 0 | 0 | 1 (1.3%) | 1 (1.3%) |
| Community Care Team Nurse | 0 | 1 | 0 | 0 | 0 | 0 | 1 (1.3%) | 1 (1.3%) |
| **Operational, Facilities & Corporate** | **6** | **0** | **0** | **0** | **4** | **3** | **13 (16.9%)** | **13 (16.5%)** |
| Housekeeper | 3 | 0 | 0 | 0 | 0 | 0 | 3 (3.9%) | 3 (3.8%) |
| Communications | 1 | 0 | 0 | 0 | 1 | 1 | 3 (3.9%) | 3 (3.8%) |
| Fundraising Team | 0 | 0 | 0 | 0 | 2 | 1 | 3 (3.9%) | 3 (3.8%) |
| Estates / Facilities Manager | 1 | 0 | 0 | 0 | 1 | 0 | 2 (2.6%) | 2 (2.5%) |
| Head of Finance | 1 | 0 | 0 | 0 | 0 | 0 | 1 (1.3%) | 1 (1.3%) |
| Events Manager | 0 | 0 | 0 | 0 | 0 | 1 | 1 (1.3%) | 1 (1.3%) |
| **Hospice Leadership, Education & QI** | **2** | **0** | **3** | **4** | **1** | **2** | **12 (15.6%)** | **12 (15.2%)** |
| Education Facilitator | 0 | 0 | 2 | 2 | 0 | 1 | 5 (6.5%) | 5 (6.3%) |
| Head of Clinical Care | 1 | 0 | 1 | 1 | 1 | 0 | 4 (5.2%) | 4 (5.1%) |
| Quality Improvement Lead | 1 | 0 | 0 | 1 | 0 | 1 | 3 (3.9%) | 3 (3.8%) |
| **Students (Non-Staff)** | **0** | **0** | **1** | **1** | **0** | **0** | **—** | **2 (2.5%)** |
| Medical Student | 0 | 0 | 1 | 0 | 0 | 0 | — | 1 (1.3%) |
| Student (unspecified) | 0 | 0 | 0 | 1 | 0 | 0 | — | 1 (1.3%) |
| **Total Staff Attendances** | **13** | **10** | **10** | **12** | **16** | **16** | **77 (100.0%)** | **—** |
| **Total Cumulative Attendances** | **13** | **10** | **11** | **13** | **16** | **16** | **—** | **79 (100.0%)** |
