## Supplementary material for "Improving evidence-based practice across professional boundaries: Pilot implementation evaluation of an interprofessional journal club toolkit in a hospice setting": Implementation Team Interviews and Refinements to the Palliative Care Journal Club Toolkit.

### Appendix - Implementation Team Interviews and Refinements to the Palliative Care Journal Club Toolkit

#### Interview recruitment, procedure, and data management

Following the close of the six-month pilot, semi-structured interviews were conducted with members of the local implementation team and senior hospice management to evaluate operational barriers, practical facilitation logistics, and sustainability factors, and to inform iterative improvements to the Toolkit prior to national dissemination.

#### Eligibility and recruitment

Eligible participants were adults (aged ≥18 years) who formed part of the local journal club implementation team responsible for setting up or delivering sessions and were able to provide informed consent. All implementation team members were invited via email and provided with a Participant Information Sheet (PIS) and electronic consent form. Participants were given at least 24 hours to consider participation (unless they chose to proceed sooner), and written electronic consent, including consent for audio/video recording, was obtained prior to each interview.

#### Interview procedure

Interviews were conducted by a researcher (SS) via Microsoft Teams, lasting between 30 and 60 minutes. A semi-structured topic guide explored: (1) facilitators and barriers to setting up the journal club using the Toolkit, (2) personal reflections on the implementation process, (3) examples of staff feedback following sessions, (4) feedback on the external mentoring and support process, (5) views on long-term sustainability, and (6) the Toolkit’s potential for adoption by other hospices.

#### Data management

All interviews were transcribed verbatim into Microsoft Word and pseudonymised using participant codes prior to analysis, after which audio recordings were destroyed. Electronic data were stored on password-protected, Lancaster University-approved secure cloud storage in accordance with Caldicott principles, the General Data Protection Regulation (GDPR), and the UK Data Protection Act 2018, to be retained for 10 years following publication.

#### Analysis

In the study protocol, qualitative interview data were planned for thematic analysis following Braun and Clarke’s six-phase framework (familiarisation with transcribed data, generating initial line-by-line codes, searching for themes, reviewing themes, defining themes, and producing the final theme list), supported by field notes and NVivo software for coding and constant comparison. The protocol initially aimed to recruit a minimum of six participants, continuing until data saturation.

Four members of the local implementation team and senior hospice management (*n* = 4) participated in the post-pilot semi-structured interviews. Because the main manuscript focused on interprofessional staff engagement and learning experiences (captured via attendance logs and the staff survey), the interview data were used pragmatically rather than for theory generation. Transcripts were reviewed and coded to identify operational barriers, facilitation needs, and specific practical adjustments required to optimise the Toolkit for wider sector use.

#### Summary of refinements made to the toolkit following the interviews

Based on the implementation team interviews, the following practical refinements were incorporated into the finalised *Palliative Care Journal Club Toolkit*:

| **Area of Toolkit** | **Interview Feedback / Observation** | **Action Taken / Toolkit Refinement** |
| --- | --- | --- |
| **Roles and Time Commitments** | Staff needed greater clarity on what each implementation role involved in practice. | Added clearer role definitions alongside realistic estimates of the time commitment required for each role. |
| **Presenter Template & Academic Barriers** | Including journal impact factor felt unnecessary and overly academic; staff also needed reassurance that templates were not rigid. | Removed the journal impact factor field from the presenter template and clarified that the template is optional and intended as a flexible guide. |
| **Certificates** | Formal certificates were not always required or desired by every participant. | Clarified that issuing presenter certificates is optional for local organisers and attendees. |
| **Scheduling & Summaries** | Organisers and staff benefited from advance notice of upcoming sessions and clear examples of post-session outputs. | Recommended using a forward timetable (listing presenter, topic, and date) to give advance notice, and added a worked example of a one-page post-session summary. |
| **Curated Articles & Video Guidance** | The curated list of example articles was found useful, and interviewees suggested a visual demonstration would help new sites. | Retained the curated article list and incorporated a mock-up video demonstrating how a journal club session runs in practice. |
| **External Support** | Light-touch external support was sufficient, with reassurance from having someone available by phone or email. | Maintained guidance emphasising low-burden, accessible check-in support rather than intensive external oversight. |
| **Capturing Quality Improvement (QI)** | Local QI initiatives emerging from sessions at the pilot hospice were a major strength that risked going unrecorded. | Added guidance and a template to help organisers capture QI projects arising from discussions for local records and future conference abstract submissions. |
| **Future Networking** | Interviewees suggested creating a shared journal club network to exchange information across organisations. | Noted the development of an inter-organisational journal club network as a priority for future consideration beyond the initial Toolkit release. |

Following these refinements, the finalised *Palliative Care Journal Club Toolkit* was formally launched in Liverpool in December 2025 and published as a free, open-access resource on the Marie Curie website (https://www.mariecurie.org.uk/research-and-policy/research/palliative-care-journal-club-toolkit)
