## Supplemental Data 1 for "Improving evidence-based practice across professional boundaries: Pilot implementation evaluation of an interprofessional journal club toolkit in a hospice setting"

### Marie Curie version of the ‘Palliative Care Journal Club Toolkit’

### by Stanley S & Nwosu AC (2025)

**PART 1: SETTING UP**

a. Team roles and responsibilities

Marie Curie version of the ‘Palliative Care Journal Club Toolkit’
by Stanley S & Nwosu AC (2025)

### Team roles & responsibilities

| Journal club lead | Journal club coordinator | Journal club support |
| --- | --- | --- |
| ▪ Help to identify future presenters.<br>▪ Source papers.<br>▪ Introduce and lead journal club sessions.<br>▪ Support for presenter throughout session.<br>▪ Facilitate discussion following presentation. | ▪ Identify and support presenters to prepare for journal club. This may involve spending one to one time with presenters to support them in developing their presentation.<br>▪ Source papers.<br>▪ Send email ahead of journal club (to include paper to be presented). *See email templates*<br>▪ Print out paper to be presented.<br>▪ Room set up on day of journal club (test IT, prepare sign in sheet, load ppt presentation if using).<br>▪ Support for presenter throughout session.<br>▪ Collect and store sign in sheet*<br>▪ Draft one page summary of journal club* *See summary template*<br>▪ Email one page summary (also include paper presented, presenters slides and link to Teams recording)* *See email templates*<br>▪ (Optional) Email certificates to presenter and attendees* See *certificate templates* | ▪ Attend journal club regularly.<br>▪ Encourage clinical staff attendance.<br>▪ Support journal club lead and co-ordinator as needed. |

*The lead, coordinator, and support can divide these responsibilities to balance the workload

### PART 2: Running a journal club

a. Journal club diary and presenter list
b. Presenter guide
c. Email template pre journal club
d. Sign in sheet

| Journal club presenters (YEAR) | | |
| --- | --- | --- |
| Date | Presenter Name | Topic (if known) |

### Journal Club Presenter Guide

*This is an optional template for use in guiding presenters through the publication and help them to extract useful information*

Name of article:

Year of publication:

Where do the authors work?

What type of study is it?

**Background:**

What (briefly) do we already know about the topic and what is not known?

What question is this study trying to answer/what is it trying to add?

**Methods:**

Who were the participants and from where were the recruited (eg hospice, hospital etc)?

Who was included and excluded?

Did they report the baseline characteristics of the population (eg age, ethnicity etc)? If there were two groups, did they compare these at baseline?

If this was a trial, did they explain how many participants dropped out?

**Results:**

What was the main outcome?

Did they look at anything else?

What were their main results?

What were the author’s conclusions? Do you agree with these?

Are there any obvious limitations or problems with the paper?

What relevance do the results have to our practice?

The discussion will then be facilitated to answer the following questions:

- **What were the main findings?**
- **Should this change practice?**
- **What are the future research questions?**

Hello Everyone,

Journal club will take place this week on [INSERT DATE AND TIME] in room [INSERT ROOM] or via Microsoft teams [INSERT LINK]

[INSERT PRESENTER NAME] will be presenting the paper [INSERT PAPER TITLE]

Look forward to seeing you there!

Best wishes

Attachments for this email:

- Paper to be presented
- Poster (if using)

### JOURNAL CLUB

**Title:**

Presented by:

Date:
Location and time:

| Name | Role | Signature |
| --- | --- | --- |

### PART 3: After journal club

a. Certificate of attendance
b. Certificate for presenter
c. Summary template for journal club discussion
d. Example of a completed journal club summary
e. Email template after journal club

Certificates are optional – delete as appropriate

Add logo

### ** NAME**

Attended (eg: Marie Curie) Journal Club

Date

……..

Paper presented –

Signed: **Lead to sign**

Certificates are optional – delete as appropriate

Add logo

### ** NAME**

Presented the following paper:

At (eg: Marie Curie) Journal Club

Date

........

Signed: **Lead to sign**

### Summary template for journal club discussion (Insert Date)

**Paper:**

**Presenter:**

**What are the main findings?**

**Should this change practice?**

**What are the research questions to guide future work?**

**Journal Club – DATE**
***Presenter Name***
***Paper Title: ‘Hospice Care Access Inequalities: a systematic review and narrative synthesis’***

Authors: Jake Tobin, Alice Rogers, Isaac Winterburn, Sebastian Tullie, Asanish Kalyanasundaram, Isla Kuhn, Stephen Barclay

Link: https://spcare.bmj.com/content/12/2/142

#### Main findings

- Systematic literature review included 130 articles, which looked at referral to or receipt of hospice care with regards to eight characteristics: diagnosis and comorbid conditions; age; gender and sexuality; marital status; ethnicity and religion; geographical factors including rurality and distance to hospice; socioeconomic factors; other characteristics.
- Included studies to those from countries with similar models of hospice care and health service provision: UK, Canada, Australia and New Zealand.
- The findings showed that inequalities in access have been found in relation to diagnosis (reduced for non-malignant disease including heart failure, respiratory disease, renal and liver failure, mental health, learning disability, dementia and neurodegenerative disease (with the exception of motor neuron disease). The oldest old (people aged 85 years and older), people from ethnic minority groups, rural and more socioeconomically deprived area are under-represented in hospice services.

#### Should this change practice?

- A lot of this is not surprising to palliative care healthcare professionals working in a hospice or hospital
- Recognition that in our locality, and within Marie Curie there has been a shift from cancer referrals to seeing increased non-malignant referrals (e.g. Liver patients)
- There is a lot of work to be done on a greater scale in terms of physical access to hospices (e.g. Transport links, satellite clinics etc)

#### Research question

- How can we better support the following communities: ethnic minority groups, homeless people, LGBTQ+ populations, HIV, diabetes and cystic fibrosis?
- How do we better understand the reasons for not accessing hospice services (particularly from those living in more deprived areas?)
- What will be the impact of the community engagement role on educating different groups on palliative care services, and informing change for accessing hospice services?

### Email template after journal club – To share following the session

Hello Everyone,

Last week journal club was presented by [INSERT NAME OF PRESENTER]. [NAME] presented the attached paper *[INSERT TITLE OF PAPER]*

Please find attached the referenced paper, [PRESENTER’S NAME] slides and a summary of the session.

You can also access a video recording of the session here: [INSERT RECORDING LINK]

[ADD ANY ACCESS ISSUES HERE]

*Example*

*For those outside of Marie Curie the link may not work as MC have changed access. If you want to view the video please email me and I can arrange access individually.*

The next journal club will take place on [INSERT DATE, TIME AND PRESENTER DETAILS IF KNOWN]

Best wishes

Attachments for this email:

- Paper presented
- Presenter’s slides (if used)
- One page summary document

### PART 4: Quality improvement

a. Plan Do Study ACT – PDSA document
b. Quality improvement template

NHS

Online library of Quality, Service Improvement and Redesign tools

### Plan, Do, Study, Act (PDSA) cycles and the model for improvement

NHS England and NHS Improvement

### Plan, Do, Study, Act (PDSA) cycles and the model for improvement

#### What is it?

The model for improvement provides a framework for developing, testing and implementing changes leading to improvement. It is based in scientific method and moderates the impulse to take immediate action with the wisdom of careful study.

Using PDSA cycles enables you to test out changes on a small scale, building on the learning from these test cycles in a structured way before wholesale implementation. This gives stakeholders the opportunity to see if the proposed change will succeed and is a powerful tool for learning from ideas that do and don’t work. This way, the process of change is safer and less disruptive for patients and staff.

#### When to use it

When planning any improvement or change to work processes, it is essential to know what you want to achieve, how you will measure improvement and to be explicit about the idea to be tested. You may not get the results you expect so it is safer and more effective to test out improvements on a small scale before implementing them across the board.

#### How to use it

The framework includes three key questions to answer before testing an improvement concept and a process for testing change ideas.

##### Key questions

1. What are we trying to accomplish? (The aims statement).
2. How will we know if the change is an improvement? What measures of success will we use?
3. What changes can we make that will result in improvement? (The change concepts to be tested).

**Figure 1: The model for improvement**

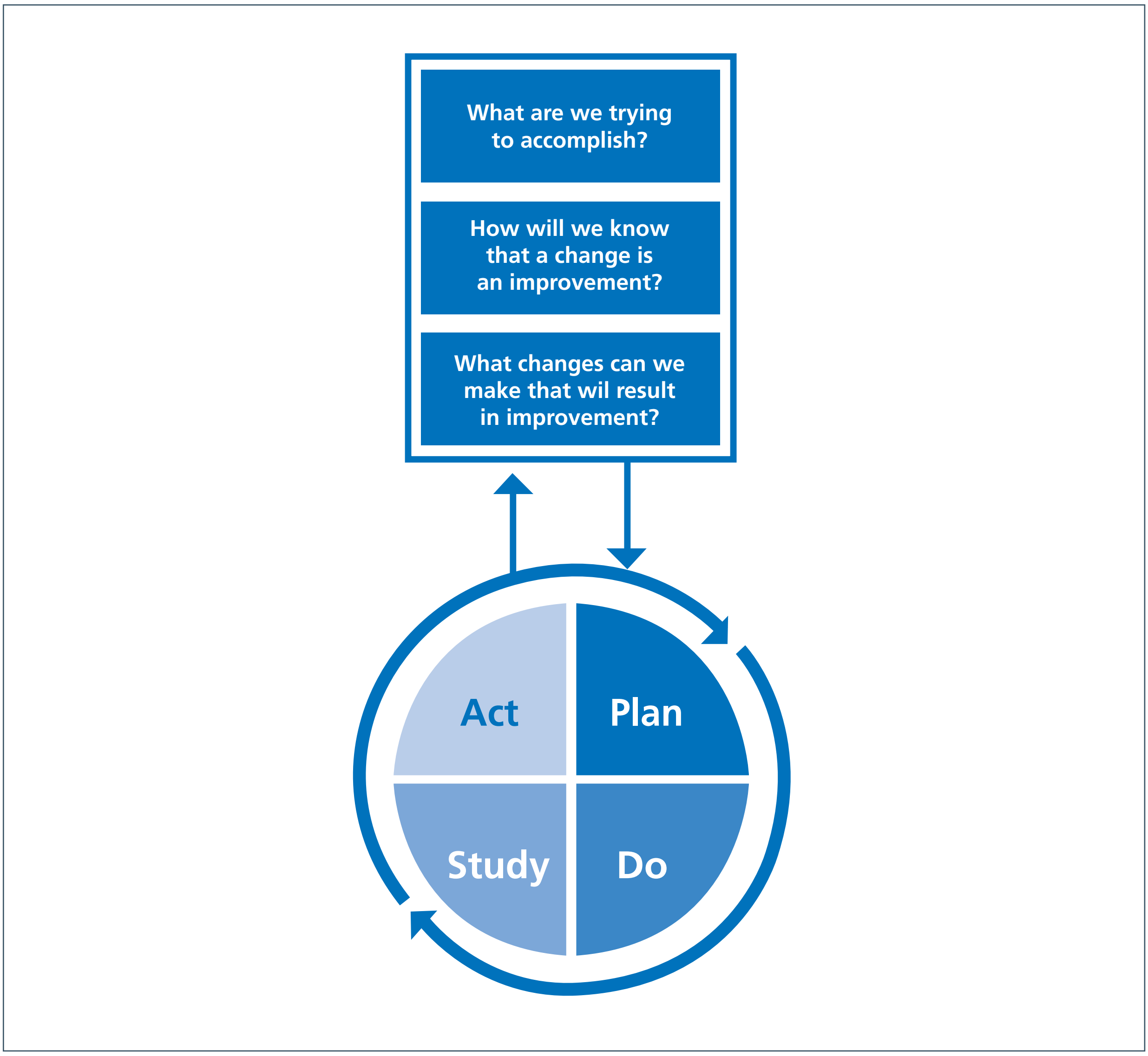

This approach has been unusual in a healthcare setting because traditionally, new ideas are often introduced without sufficient testing.

The four stages of the PDSA cycle are:

**Plan** – the change to be tested or implemented

**Do** – carry out the test or change

**Study** – based on the measurable outcomes agreed before starting out, collect data before and after the change and reflect on the impact of the change and what was learned

**Act** – plan the next change cycle or full implementation.

**Figure 2: PDSA cycle**

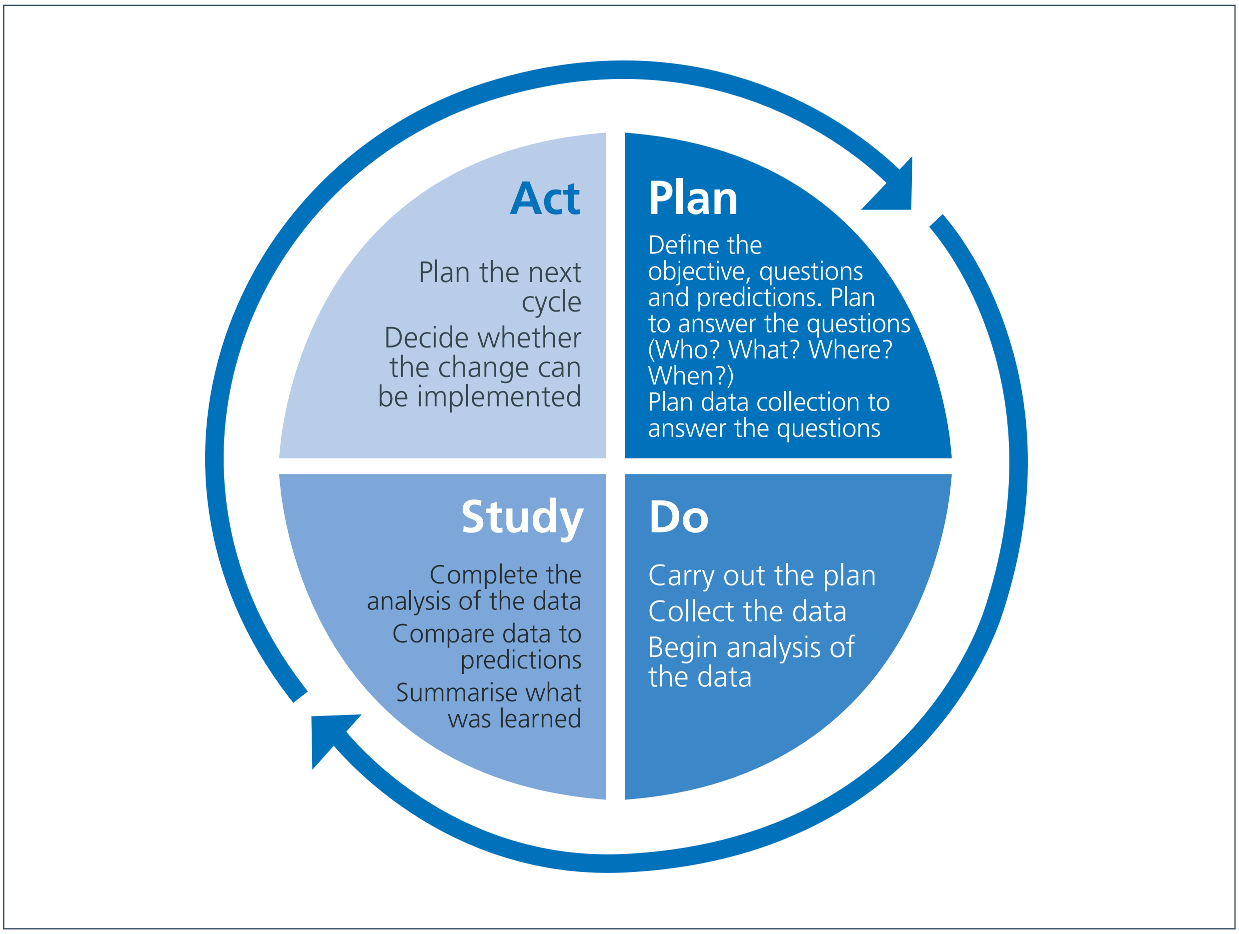

As with any change, ownership is key to implementing the improvement successfully. If you involve a range of colleagues in trying something out on a small scale before it is fully operational, you will reduce the barriers to change.

#### Step 1

Start by answering the three essential questions.

*1. What are we trying to accomplish?*

Teams need to set clear and focused goals with measurable targets. These goals require clinical leadership and should focus on problems that cause concern, as well as on patients and staff. They should be relevant to the length of the project and be bold in aspiration.

An example of an aims statement from cancer services:

To improve access, speed of diagnosis, speed of starting treatment and patient care for people who are suspected of having bowel cancer. This will be achieved by:

- Introducing booked admissions and appointments. Target: more than 95% of patients
- Reducing the time from GP referral to first definitive treatment to less than 15 weeks
- Ensuring that over 80% of patients are discussed by the multidisciplinary team.

*2. How do we know if the change is an improvement?*

In order to answer this question, you will need to measure outcomes such as reduction in waiting time. If we make a change, this should affect the measures and demonstrate over time whether the change has led to sustainable improvement. The measures in this model are tools for learning and demonstrating improvement, not for judgement.

Each project team should collect data to demonstrate whether changes result in improvement, reporting progress monthly on time series graphs known as **run charts** or **statistical process control (SPC) charts**.

You may also want to undertake a qualitative analysis through patient questionnaires. (See **gaining insights from/working in partnership with health service users**)

*3. What changes can we make that will result in improvement?*

There are many potential changes your team could make. However, evidence from scientific literature and previous improvement programmes suggests that a small number of changes are most likely to result in improvement.

The Cancer Service Collaborative identified twenty eight change principles grouped into four areas.

1. Connect up the patient journey.
2. Develop the team around the patient journey.
3. Make the patient and care experience central to every stage of the journey.
4. Make sure there is capacity to meet patients’ needs at every stage of the journey.

#### Step 2

You should now start the PDSA cycle. There may be several PDSA cycles running sequentially (figure 3), or even simultaneously (figure 4). Sequential cycles are common when the study reveals results that suggest a different approach is needed.

**Figure 3: Sequential PDSA cycles**

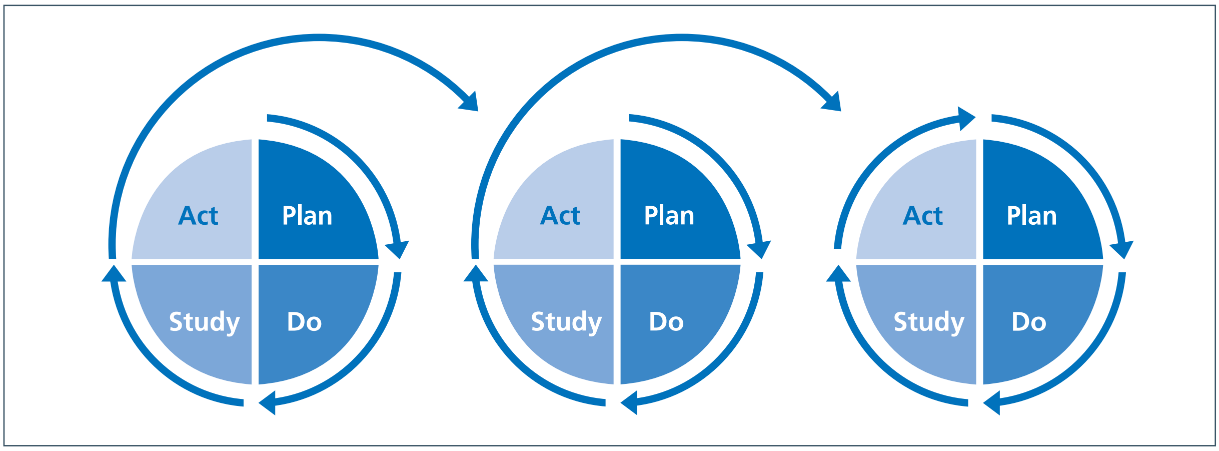

**Figure 4: Simultaneous PDSA cycles**

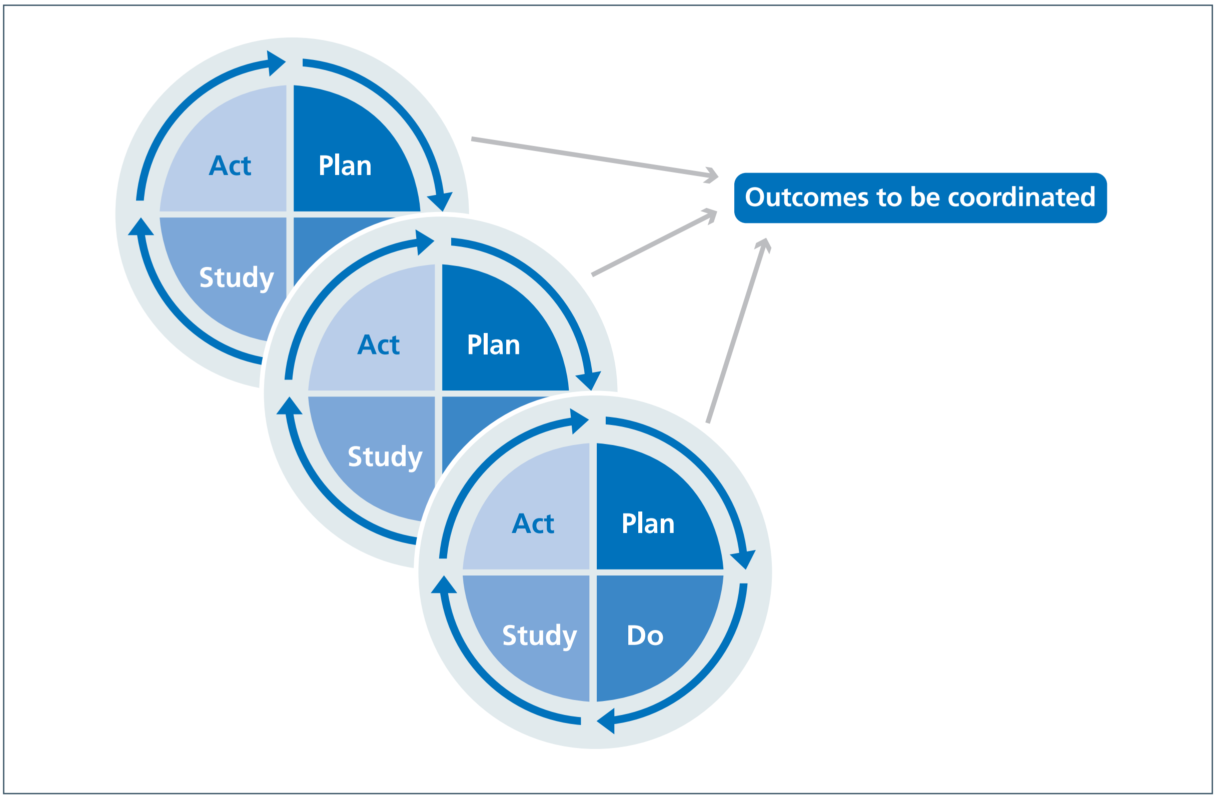

Simultaneous cycles may occur when the changes are more complex, possibly involving several departments. It is important that you identify any interactions between simultaneous cycles, as a change in method in one cycle may alter the impact of another somewhere else.

##### Step 3

Record you PDSAs over time to capture the learning and to demonstrate the improvement journey, which is often lost or not recorded. You could use the template opposite.

#### TIPS

- **Plan multiple cycles to test ideas.**
- **Test on a really small scale. For example, start with one patient or one clinician at one afternoon clinic and increase the numbers as you refine the ideas.**
- **Test the proposed change with people who believe in the improvement. Don’t try to convert people into accepting the change at this stage.**
- **Only implement the idea when you’re confident you have considered and tested all the possible ways of achieving the change.**

**Figure 5: project management PDSA template**

**TEAM:**

**Date:**

#### AIM

**Question you want answered with this test:**

| Describe your first (or next) test of change | Person responsible | When to be done | Where to be done |
| --- | --- | --- | --- |

#### PLAN

| List the tasks needed to set up this test of change | Person responsible | When to be done | Where to be done |
| --- | --- | --- | --- |

## DO

**RUN THE TEST**

#### STUDY

*Describe what actually happened when you ran the test*

*Describe the measured results and how they compared to the predictions and what you learned from the cycle*

#### ACT

*Describe modifications for the next cycle based on what you learned*

#### What next?

Continue with new PDSA cycles and continuous service improvement.

Having identified the changes with the greatest benefits, the next stage is to fully implement the change. This will require a **stakeholder analysis**. You will possibly need to use aspects of **project management** and **benefits realisation**.

#### Additional resources

Langley, K, Nolan, K and Nolan, T *et al.* (1996) *The Improvement Guide: A Practical Approach to Enhancing Organisational Performance*, San Francisco: Jossey-Bass

The Institute for Healthcare Improvement has lots of information on improvement models and PDSA cycles (www.ihi.org).

#### Background

The Plan, Do, Study, Act (PDSA) cycle started out as the Plan, Do, Check, Act cycle and was introduced by Walter Shewart in the 1920s. It formed the basis of Dr WE Deming’s approach to organisational development and leadership.

| Date | **Topic** |
| --- | --- |
| *09/01/2019* | ***(e.g.) Hyoscine Butylbromide for the Management of Death Rattle: Sooner Rather*** [illegible] |

| Presenter | Research / Quality improvement questions identified |
| --- | --- |
| *(e.g. Dr Tom Steele)* | *(e.g.) What are the information needs of patients, family’s and staff about the* [illegible] |

| Link to paper/ other resources |
| --- |
| *https://www.ncbi.nlm.nih.gov/pubmed/30172864* |
